# Context-Aware Hematological Intelligence: I. Utility and Discordance of Iron Biomarkers in Anemia

**DOI:** 10.64898/2026.12.16.26370629

**Authors:** Aakash Adhya, Nilotpal Banerjee, Prathit Chatterjee

**Affiliations:** Center for Computational Natural Sciences and Bioinformatics, International Institute of Information Technology Hyderabad, Gachibowli 50032, India; IHub-Data, India International Institute of Information Technology Hyderabad, Gachibowli 50032, India; Department of Pathology, Spandan Hospital, A Unit of Spandan Advance Medicare Pvt. Ltd., VIP Road, Kolkata 700059, India; Department of Biological Sciences, Indian Institute of Science Education and Research, Bhopal, Bhauri, 462066, India; OmniHemEI Health Intelligence Private Limited, Kolkata 700059, India

**Keywords:** iron deficiency anemia, biomarker discordance, ferritin, soluble transferrin receptor, transferrin saturation, machine learning, predictive modeling

## Abstract

Iron deficiency is the leading cause of anemia globally. Iron-dependent biomarkers like serum ferritin (iron-storage protein), transferrin saturation (TSAT; marker of circulating transport iron) and soluble transferrin receptor (sTfR; marker for blood-iron status) frequently yield discordant results in the same individuals. The population-level epidemiology of this discordance and the downstream consequences remain poorly characterized. To characterize these relationships, we developed and evaluated statistical models incorporating iron biomarkers and demographic and clinical covariates to identify factors associated with anemia and biomarker discordance. We conducted cross-sectional analyses of 5,066 individuals from three consecutive cycles of the National Health and Nutrition Examination Survey (NHANES 2013–2018) with complete ferritin, TSAT and sTfR data. Pairwise discordance between ferritin (cutoff <30 ng/mL), TSAT (<20%), and sTfR (>4.4 mg/L) was calculated. Results were stratified by sex, age, race/ethnicity, body mass index (BMI), C-reactive protein (CRP) levels, and diabetes status. Biomarker discordance was common, systematic, and demographically patterned. Women showed nearly double the discordance rates of men. Ferritin added no discriminative value for anemia under systemic inflammation, whereas TSAT and sTfR improved discrimination in every stratum. These findings suggest that relying on a single biomarker, particularly ferritin, might result in systematic under-diagnosis of iron deficiency in clinical populations.

**Graphical Abstract:** 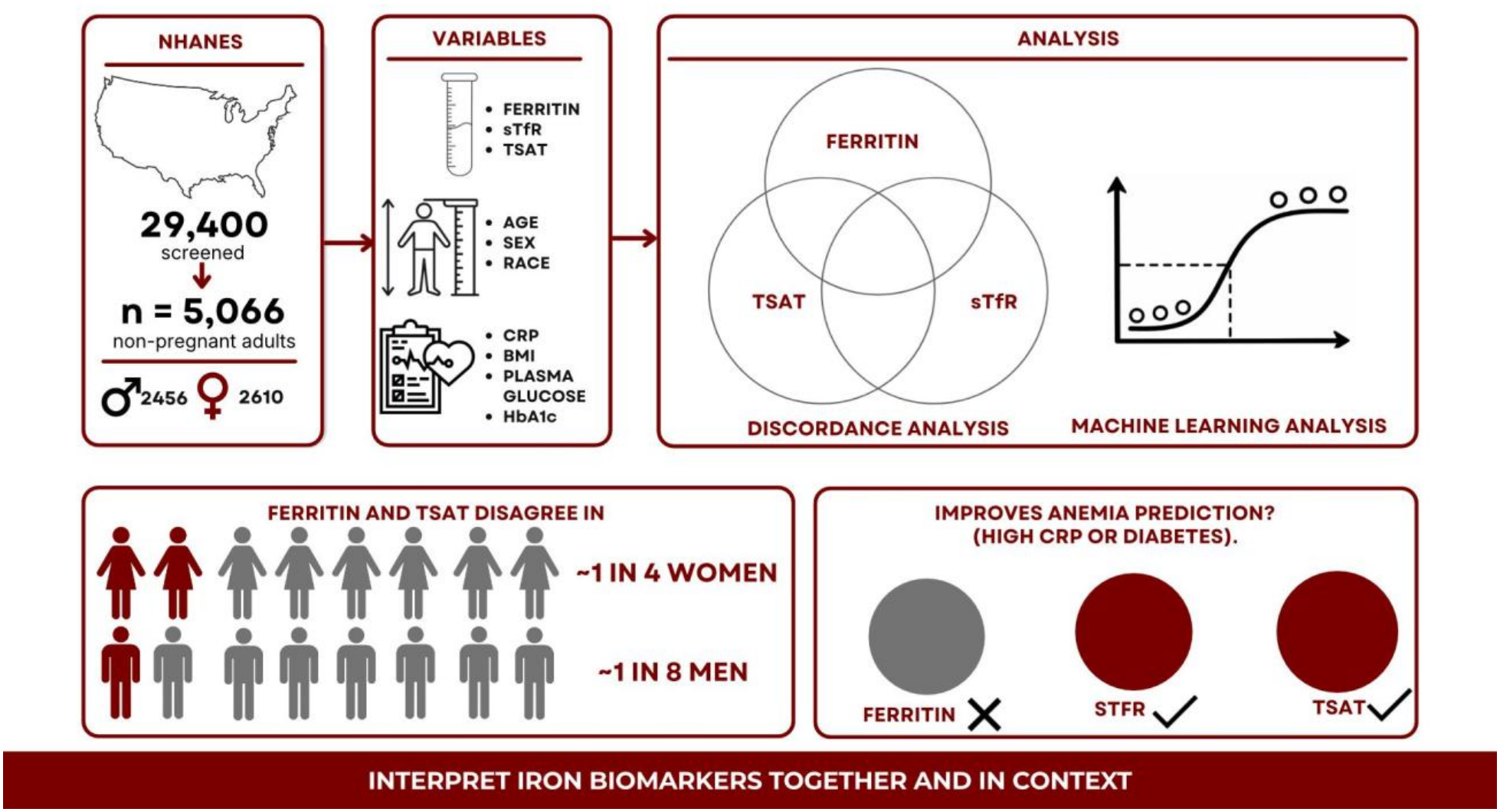

## 1. Introduction

Anemia, commonly defined as a condition characterized by a reduction in the number of red blood cells (or the amount of hemoglobin), is a highly significant clinical condition across the population. ^1^ Estimates from the Global Burden of Disease (GBD) show that approximately 24.3% of the population was anemic in 2021 (≈1.92 billion people), with variation by age, sex, race, genetics and geography.^2^ The causes of anemia are multifactorial: dietary iron deficiency (DID) is the leading cause worldwide, with anemia of chronic disease (ACD) being the second most common etiology.^3^ Anemia disproportionately affects older adults, racial/ethnic minorities and individuals suffering from diseases like chronic kidney disease, diabetes, and hyperuricemia.^4^ Anemia arises from diverse etiologies, including nutritional deficiencies (iron, vitamin B12, folate), inflammatory conditions, genetic disorders (e.g., thalassemia, sickle cell disease), bone marrow failure syndromes (aplastic anemia, myelodysplastic syndromes) and acute or chronic blood loss. These pathways may overlap in clinical settings, contributing to heterogeneous and multifactorial presentations (Figure 1). Given that iron deficiency (ID) accounts for most anemia cases globally, it becomes imperative to understand and distinguish true ID prognosis from other anemia subtypes. Within this heterogeneous landscape of anemia etiologies, DID remains the most common and clinically actionable subtype. Clinical assessment primarily relies on ferritin, which is a measure of total physiological iron content. However, ferritin acts as an acute-phase reactant, meaning its levels rise in response to inflammation, infection or other comorbidities, thereby potentially masking true ID.^5,6^ Transferrin saturation (TSAT), calculated as the ratio of serum iron to total iron-binding capacity (TIBC), reflects circulating iron available for erythropoiesis. TSAT decreases in ID but is also prone to inflammation and diurnal variation. Unlike ferritin, soluble transferrin receptor (sTfR) is generally considered to be insensitive to acute or chronic inflammation.^7–9^ sTfR is therefore considered particularly useful in people with inflammation, infection or chronic disease, in whom ferritin may not reflect true iron status.^3^

**Figure 1.**
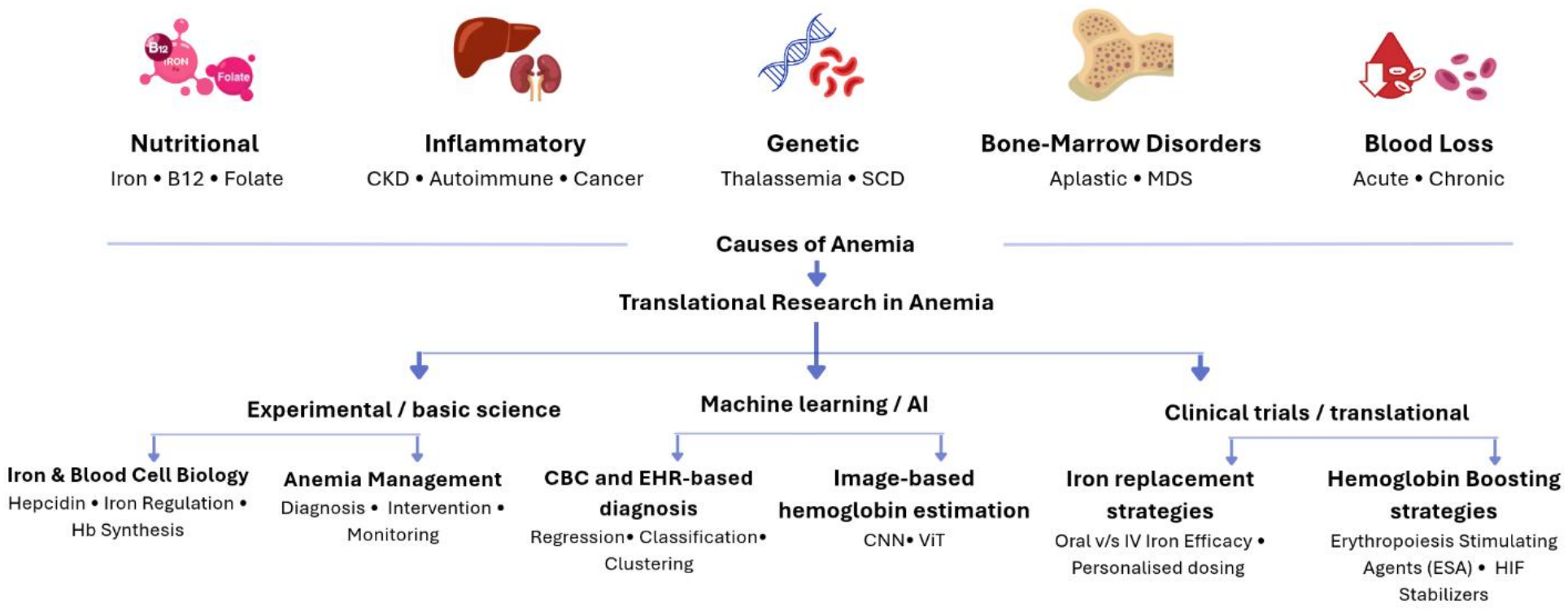
Overview of anemia aetiologies and the translational research framework. Anemia arises from diverse causes, including nutritional deficiencies, inflammatory conditions (eg. Chronic Kidney Disease (CKD)), genetic disorders (eg. Sickle Cell Disease (SCD)), bone marrow disorders (eg. Myelodysplastic Syndromes (MDS)), and acute or chronic blood loss. The translational research framework integrates three complementary domains: experimental and basic science, machine learning (ML) and artificial intelligence (AI), and clinical/translational research, encompassing mechanistic investigations, diagnostic and management strategies, computational classification and prediction, and therapeutic interventions.

In practice, however, these biomarkers often yield discordant results from the same patient. Clinicians frequently encounter cases where ferritin is normal or high (suggesting adequate iron stores) while TSAT or sTfR indicate deficiency, or vice versa.^4,5^ The discordance in biomarkers further complicates diagnosis of ID, eventually affecting anemia diagnosis. Previous research documenting such discordance has focused on specific patient groups (e.g., dialysis, inflammatory bowel disease, chronic kidney disease), leaving a gap in knowledge about the frequency and drivers of discordance in broadly representative adult populations.^6–10^ This clinical ambiguity underscores the need for integrative approaches that bridge the mechanistic understanding of iron metabolism with computational models capable of resolving multi-marker relationships.

Concurrently, artificial intelligence and machine learning (AI/ML) are increasingly applied to biomedical data to model complex, high-dimensional relationships that are difficult to capture using conventional approaches.^11–13^ As illustrated in Figure 1 (bottom panel), these methods are being explored across diagnostic modeling and decision support in clinical research. However, existing applications remain limited by methodological constraints, including limited external validation, and restricted population diversity. More fundamentally, most models use ferritin alone as their reference standard, the same biomarker whose susceptibility to inflammation motivates the need for multi-marker frameworks.^14–16^ Fairness analyses across racial and ethnic groups, which consistently show systematic differences in biomarker concentrations, remain almost entirely absent from the literature.

Using data from 5,066 nationally representative US adults in NHANES 2013–2018, including 2,456 men and 2,610 women spanning diverse ages and five racial/ethnic groups, we examined the patterns of discordance in diagnosis using commonly used iron biomarkers (ferritin, sTfR, TSAT). Machine learning models, including XGBoost,^17^ random forest,^18^ and logistic regression were used to calculate the independent contribution of each biomarker in anemia prediction and assess how inflammation, diabetes, and obesity influenced their performance. The results presented here challenge ferritin-centered diagnostic frameworks and highlight potential limitations in current approaches to iron deficiency assessment.

This study is the first of a three-part series, Context-Aware Hematological Intelligence, which examines how the context in which hematological markers are measured shapes their interpretation and the behavior of models built on them. The series rests on the premise that a laboratory value does not carry a fixed meaning, and that the same measurement may point to different underlying states depending on the physiology, disease and data from which it arises. Part I addresses physiological context, asking how inflammation, adiposity and glycemic status alter the agreement between iron biomarkers and their value in classifying anemia. Part II examines disease context, using chronic kidney disease as a setting in which erythropoietin deficiency, inflammation and iron-restricted erythropoiesis converge, and asks whether the predictors, biomarker relationships and prognosis of anemia change as kidney function declines. Part III turns to data context: because nationally representative surveys lack the hemoglobin fractionation needed to study inherited disorders, it examines how the composition and integrity of public thalassemia datasets limit what routine blood counts can reveal. Together, the three studies move from the individual to the disease, to the data, and test whether context-aware interpretation is needed at each level.^19,20^

Interpreting iron biomarkers is especially difficult in conditions where anemia arises from more than one mechanism. Recent work has used machine learning to characterize anemia in chronic kidney disease and its association with mortality, and to distinguish iron deficiency anemia from thalassemia using routine hematological parameters.^21,22^ These efforts highlight the need to understand how individual iron biomarkers behave across clinical contexts before they are used as inputs or reference labels in predictive models.

## 2. Materials and Methods

### 2.1. Data Sources

The National Health and Nutrition Examination Survey (NHANES), administered by the National Center for Health Statistics (NCHS), employs a complex, multistage probability sampling design to obtain health and nutritional information representative of the civilian, non-institutionalized population of the United States. Data are collected through household interviews, standardized health examinations, and laboratory investigations. Detailed descriptions of the survey methodology, sampling framework, and publicly available datasets are provided by NCHS (https://www.cdc.gov/nchs/nhanes/). Since the data utilized from the source is publicly available, ethical approval and informed consent were not required for this secondary analysis.

### 2.2. Study Design and Population

We extracted the cross-sectional NHANES data (29,400 participants) across three cycles: 2013–2014, 2015–2016 and 2017–2018. We restricted the analytic cohort to non-pregnant adults. Participants were subsequently excluded if they had missing data for the primary iron markers, specifically ferritin, soluble transferrin receptor (sTfR) and transferrin saturation (TSAT). TSAT was calculated as serum iron divided by total iron-binding capacity (TIBC), multiplied by 100.

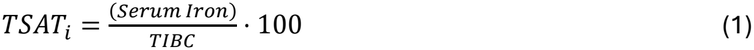

The final analytic sample consisted of 5,066 individuals. Cohort selection is summarized in Figure S1.

### 2.3. Laboratory Variables and Covariates

Hemoglobin concentration was obtained from NHANES to define anemia status according to WHO criteria: hemoglobin <13 g/dL in men and <12 g/dL in non-pregnant women. Laboratory and anthropometric variables included serum ferritin, sTfR, C-reactive protein (CRP), body mass index (BMI), fasting plasma glucose and glycated hemoglobin (HbA1c). Diabetes was defined as HbA1c ≥ 6.5% or fasting plasma glucose ≥ 126 mg/dL. Age, sex and race/ethnicity were included as covariates. Biomarker cut-offs, discordance definitions and covariates are detailed in the Supporting Information.

Iron deficiency (ID) was defined for each biomarker (ferritin, sTfR, TSAT) as a binary indicator for participant i

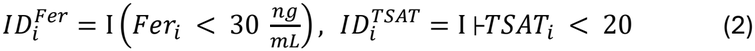

Pairwise discordance between biomarkers A and B was defined as

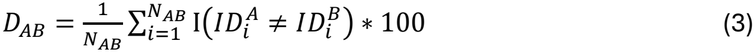

where Ι(⋅) is the indicator function and *N_AB_* is the number of participants with complete data for both A and B. Sensitivity analyses used alternative thresholds (ferritin 15 and 50 ng/mL; sTfR 3.5 mg/L; TSAT 16%) and are reported in Table S1.

### 2.4. Statistical Analyses and AI/ML

Anemia prevalence and discordance rates were stratified by age, sex, race/ethnicity, BMI, diabetes and inflammation status. Prevalence estimates and subgroup analyses incorporated NHANES survey weights to account for the complex sampling design and generate nationally representative estimates.

To assess the diagnostic performance of iron biomarkers for anemia classification, four machine-learning algorithms (logistic regression, random forest, support vector machine, and XGBoost) were trained using six incremental feature sets consisting of demographic variables (age, sex, race/ethnicity) and combinations of ferritin, TSAT, and sTfR. Model performance was evaluated using 10-fold cross-validation with area under the receiver operating characteristic curve (AUC) and F1 score as primary metrics. Feature importance was assessed using SHAP (SHapley Additive exPlanations)^23^ values derived from the logistic regression model.

Machine-learning analyses were conducted in Python 3.11 using the scikit-learn,^24^ scipy,^25^ and shap^23^ libraries. All prevalence, discordance, and subgroup analyses incorporated NHANES survey weights and were performed in R using the survey and dplyr packages.^26^

## 3. Results

### 3.1. Demographic Patterns in Iron Biomarker Discordance

Full prevalence and discordance estimates, with 95% confidence intervals, are provided in Table 1.

**Table 1.** Anemia Prevalence and Iron Marker Discordance by Demographic and Clinical Characteristics. Values are survey-weighted percentages (95% CI). NH, non-Hispanic; CRP, C-reactive protein (mg/L); BMI, body mass index (kg/m²); TSAT, transferrin saturation; sTfR, soluble transferrin receptor.

| **Category** | **Subgroup** | **N** | **Anemia Prevalence (95% CI)** | **Ferritin vs. TSAT (%) discordance** | **Ferritin vs. sTfR (%) discordance** | **TSAT vs. sTfR (%) discordance** |
|---|---|---|---|---|---|---|
| Age | 18–40 years | 1,643 | 5.5 (4.3–6.7) | 22.8 (20.3–25.2) | 17.4 (15.7–19.1) | 22.4 (20.6–24.1) |
| Age | 40–60 years | 1,540 | 5.6 (3.9–7.3) | 18.3 (16.2–20.3) | 11.2 (8.9–13.5) | 19.0 (17.0–21.0) |
| Age | ≥60 years | 1,883 | 9.7 (7.3–12.1) | 17.0 (14.8–19.1) | 11.1 (9.2–13.0) | 16.0 (13.4–18.5) |
| Sex | Men | 2,456 | 4.3 (3.2–5.5) | 12.4 (10.7–14.1) | 7.5 (5.5–9.6) | 14.0 (12.5–15.6) |
| Sex | Women | 2,610 | 9.0 (7.3–10.8) | 26.3 (23.7–28.8) | 19.1 (17.4–20.8) | 24.4 (22.7–26.2) |
| Race/ethnicity | Mexican American | 709 | 5.5 (3.6–7.4) | 19.7 (16.2–23.3) | 13.5 (10.2–16.8) | 19.6 (16.2–23.1) |
| Race/ethnicity | Other Hispanic | 482 | 8.1 (4.6–11.5) | 22.2 (18.6–25.8) | 19.4 (14.6–24.2) | 22.0 (18.4–25.6) |
| Race/ethnicity | NH White | 1,776 | 4.9 (3.4–6.4) | 18.6 (17.0–20.2) | 11.9 (10.1–13.8) | 17.4 (16.0–18.8) |
| Race/ethnicity | NH Black | 1,129 | 18.5 (16.6–20.4) | 22.1 (19.8–24.4) | 20.2 (16.4–23.9) | 25.4 (21.7–29.2) |
| Race/ethnicity | NH Asian | 699 | 7.5 (5.0–9.9) | 18.7 (15.7–21.6) | 14.0 (11.2–16.8) | 22.0 (18.4–25.7) |
| Inflammation | Men (CRP ≤ 3) | 1,695 | 3.4 (2.3–4.4) | 8.3 (6.7–9.9) | 5.7 (3.7–7.6) | 10.0 (8.0–12.0) |
| Inflammation | Men (CRP > 3) | 750 | 6.5 (4.5–8.4) | 22.3 (17.4–27.1) | 11.9 (7.8–15.9) | 23.7 (19.4–28.0) |
| Inflammation | Women (CRP ≤ 3) | 1,531 | 8.3 (6.5–10.1) | 22.5 (19.7–25.3) | 20.1 (18.1–22.1) | 18.1 (16.3–19.9) |
| Inflammation | Women (CRP > 3) | 1,067 | 10.0 (7.7–12.4) | 32.2 (28.4–36.0) | 17.5 (14.3–20.6) | 34.0 (31.2–36.8) |
| BMI | Men (<25) | 622 | 6.0 (3.8–8.3) | 10.0 (7.2–12.8) | 3.7 (1.3–6.1) | 10.2 (7.4–13.1) |
| BMI | Men (25–30) | 860 | 4.6 (2.7–6.6) | 9.6 (7.7–11.6) | 7.5 (4.3–10.7) | 11.6 (8.8–14.3) |
| BMI | Men (≥30) | 931 | 2.5 (1.6–3.4) | 15.3 (12.1–18.6) | 9.7 (6.6–12.8) | 17.5 (14.3–20.7) |
| BMI | Women (<25) | 742 | 7.2 (4.9–9.5) | 24.8 (20.5–29.0) | 24.1 (21.1–27.2) | 18.8 (14.9–22.7) |
| BMI | Women (25–30) | 720 | 6.5 (5.0–8.0) | 23.7 (20.1–27.3) | 16.1 (13.6–18.7) | 21.3 (17.5–25.1) |
| BMI | Women (≥30) | 1,107 | 11.6 (8.7–14.5) | 29.2 (23.9–34.5) | 17.3 (14.4–20.2) | 30.7 (26.5–35.0) |
| Diabetes | Men, no diabetes | 936 | 2.5 (1.1–3.9) | 10.1 (7.5–12.8) | 6.8 (3.8–9.9) | 11.9 (9.5–14.4) |
| Diabetes | Men, diabetes | 437 | 12.2 (7.1–17.3) | 12.5 (8.8–16.3) | 15.3 (11.0–19.7) | 20.5 (15.3–25.7) |
| Diabetes | Women, no diabetes | 1,038 | 9.5 (7.0–11.9) | 24.9 (20.8–29.0) | 21.5 (18.6–24.5) | 22.5 (19.5–25.5) |
| Diabetes | Women, diabetes | 398 | 12.8 (7.5–18.0) | 30.0 (23.2–36.9) | 20.4 (13.7–27.0) | 27.1 (22.0–32.1) |

#### 3.1.1. Age

Anemia prevalence was higher in older age groups, ranging from 5.5% among adults aged 18–40 years to 9.7% among those aged 60 years and above. In contrast, discordance between iron biomarkers was generally lower in older age groups. Ferritin–TSAT discordance was highest among younger adults (22.8%) and lowest in the oldest age group (17.0%). A comparable age-related gradient was observed for both the ferritin–sTfR and TSAT–sTfR comparisons.

#### 3.1.2. Sex

Women had a higher prevalence of anemia than men (9.0% versus 4.3%) and greater discordance across all biomarker comparisons. Among men, ferritin–TSAT discordance was 12.4% and TSAT–sTfR discordance was 14.0%. The corresponding values among women were 26.3% and 24.4%. Discordance was therefore approximately twice as frequent in women as in men.

#### 3.1.3. Race and Ethnicity

Differences in biomarker discordance across racial and ethnic groups were modest compared with those by age and sex. Ferritin–TSAT discordance ranged from 18.6% in non-Hispanic (NH) White adults to 22.1% among NH Black participants. NH Black participants exhibited the highest anemia prevalence (18.5%) and the highest TSAT–sTfR discordance in the cohort (25.4%). Taken together, racial and ethnic variation in biomarker agreement was smaller in magnitude than the differences observed by sex or age.

#### 3.1.4. Inflammation-Stratified Discordance

Of the analytic cohort, 5,043 participants had complete data on C-reactive protein (CRP) and all three iron biomarkers. Within this subset, elevated CRP (>3 mg/L) was associated with greater discordance between iron biomarkers. The pattern of this association differed by sex.

Among males with low CRP (≤3 mg/L), discordance among biomarkers remained relatively modest, with ferritin–TSAT discordance at 8.3%, ferritin–sTfR at 5.7% and TSAT–sTfR at 10.0%. In contrast, men with elevated CRP (>3 mg/L; n=750) demonstrated markedly greater discordance across all biomarker comparisons. Ferritin–TSAT disagreement doubled to more than 22.3%, while ferritin–sTfR discordance increased to 11.9%.

Among women, discordance was already substantial in the absence of systemic inflammation and exceeded that observed among men with elevated CRP for several comparisons. In women with elevated CRP, discordance increased further for the comparisons involving TSAT, reaching 32.2% for ferritin–TSAT and 34.0% for TSAT–sTfR. Ferritin–sTfR discordance did not increase and was marginally lower in this group. The association between inflammation and discordance in women was therefore confined principally to comparisons involving TSAT.

#### 3.1.5. BMI-Stratified Discordance

Biomarker discordance was generally greatest in the obese category. In men, ferritin–TSAT discordance rose from 10.0% in the normal-weight category (BMI < 25 kg/m²) to 15.3% in the obese category (BMI ≥ 30 kg/m²).

Women showed higher discordance rates than men across all BMI strata. Among obese women, ferritin–TSAT discordance reached 29.2% and TSAT–sTfR discordance reached 30.7%. Anemia prevalence was also highest in this group (11.6%). Across both sexes, the TSAT–sTfR comparison showed the largest absolute increase in discordance with increasing BMI, while the ferritin–sTfR relationship remained comparatively more stable in women.

#### 3.1.6. Diabetes-Stratified Discordance

Among 2,809 adults with fasting glucose or HbA1c measurements, participants with diabetes generally demonstrated higher levels of discordance between biomarkers compared to those without diabetes.

In men without diabetes, discordance remained modest, with ferritin–TSAT discordance at 10.1%, ferritin–sTfR at 6.8% and TSAT–sTfR at 11.9%. Men with diabetes demonstrated higher discordance across all iron-biomarker comparisons. Ferritin–TSAT increased to 12.5%, while ferritin–sTfR rose to 15.3%.

Women demonstrated substantially greater discordance between iron biomarkers than men across both diabetes strata. Among females without diabetes, discordance was already considerable, with ferritin–TSAT disagreement at 24.9%, and TSAT–sTfR at 22.5%. In the presence of diabetes, ferritin–TSAT discordance increased to 30.0% while TSAT–sTfR disagreement rose to 27.1%. These findings suggest that metabolic dysfunction is associated with greater divergence between storage, circulating and cellular iron biomarkers.

Taken together, discordance was observed across all demographic and clinical strata examined. Its magnitude was greatest among women and among participants with systemic inflammation, elevated BMI or diabetes. In each of the strata, comparisons involving TSAT showed the largest and most consistent differences. Ferritin–sTfR discordance was comparatively less responsive to inflammatory and metabolic status, particularly among women.

### 3.2. Machine Learning Classification of Anemia Across Iron Biomarker Feature Sets

To determine whether the observed patterns of discordance were reflected in predictive performance, four classification algorithms were evaluated: logistic regression, XGBoost, random forest and support vector machine. Each was trained on incremental feature sets and assessed by 10-fold cross-validated AUC and F1 score (Figure 2). The baseline demographic model (age, sex and race/ethnicity) yielded F1 scores of zero for logistic regression and the support vector machine, and approximately 0.1 for XGBoost and random forest (Figure 2a–d). This indicates that demographic characteristics alone did not meaningfully discriminate anemia in this class-imbalanced cohort.

**Figure 2.**
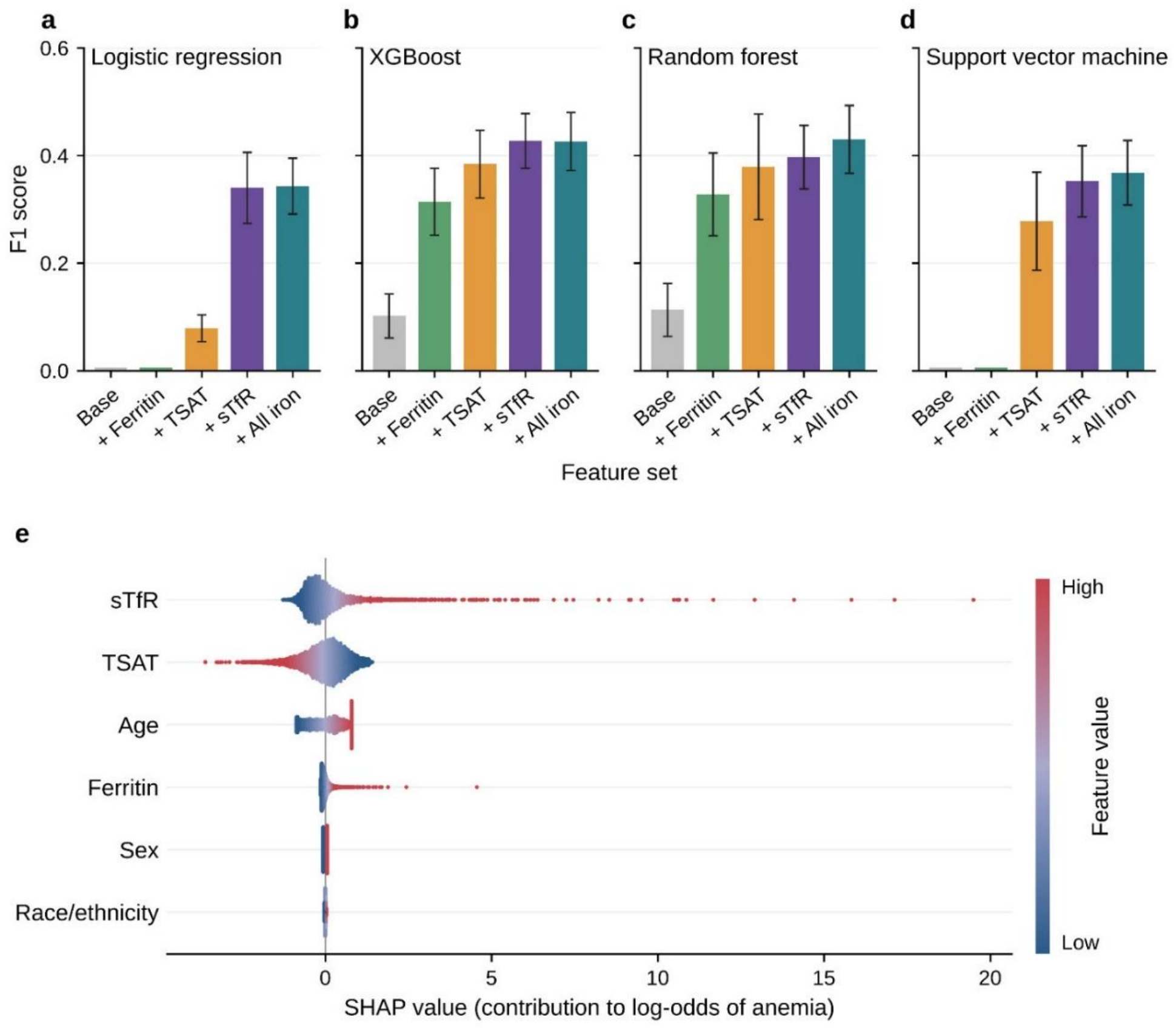
Contribution of iron biomarkers to anemia classification. **a–d.** F1 scores (mean ± s.d., 10-fold cross-validation) for each feature set across four classifiers. **e.** SHAP values for the logistic regression model incorporating demographic variables and all iron biomarkers.

The addition of iron biomarkers produced a consistent ordering of predictive contribution. Among single-marker models, adding sTfR yielded the highest F1 score in all four algorithms, followed by TSAT (Figure 2a–d). The contribution of ferritin depended on model class. In logistic regression and the support vector machine, ferritin did not improve minority-class F1 (Figure 2a, d). In XGBoost and random forest, ferritin produced a substantial improvement over baseline, although the resulting F1 scores remained below those achieved with TSAT or sTfR (Figure 2b, c). This suggests that ferritin’s predictive information is captured mainly through non-linear relationships. The ensemble models achieved higher F1 scores overall than the linear and kernel-based classifiers. In no algorithm did the model incorporating all three biomarkers improve more than marginally on the sTfR-supplemented model (Figure 2a–d). sTfR therefore accounted for most of the predictive signal available from these features.

To characterize individual feature contributions, SHAP values were derived from the logistic regression model incorporating demographic variables and all three iron biomarkers (Figure 2e). sTfR made the largest contribution to model output, with a right-skewed distribution in which higher sTfR concentrations were associated with an increased predicted probability of anemia. TSAT made the second-largest contribution, with lower values associated with an increased predicted probability of anemia. Age made the third-largest contribution, and sex and race/ethnicity contributed negligibly. Ferritin SHAP values were narrowly distributed around zero. Appreciable influence was confined to a small number of observations with high ferritin concentrations, which shifted predictions toward anemia. The direction of this effect is consistent with ferritin’s elevation in inflammatory states rather than with its behavior in iron deficiency. Within the linear model, ferritin therefore contributed limited additional discriminative information when sTfR and TSAT were available.

### 3.3. Context-Dependent Predictive Utility of Iron Biomarkers Across Clinical Strata

To assess whether each biomarker’s predictive contribution varied with clinical context, the change in AUC conferred by each biomarker over the demographic baseline was estimated separately within strata defined by inflammatory status, diabetes status and BMI (Figure 3).

**Figure 3.**
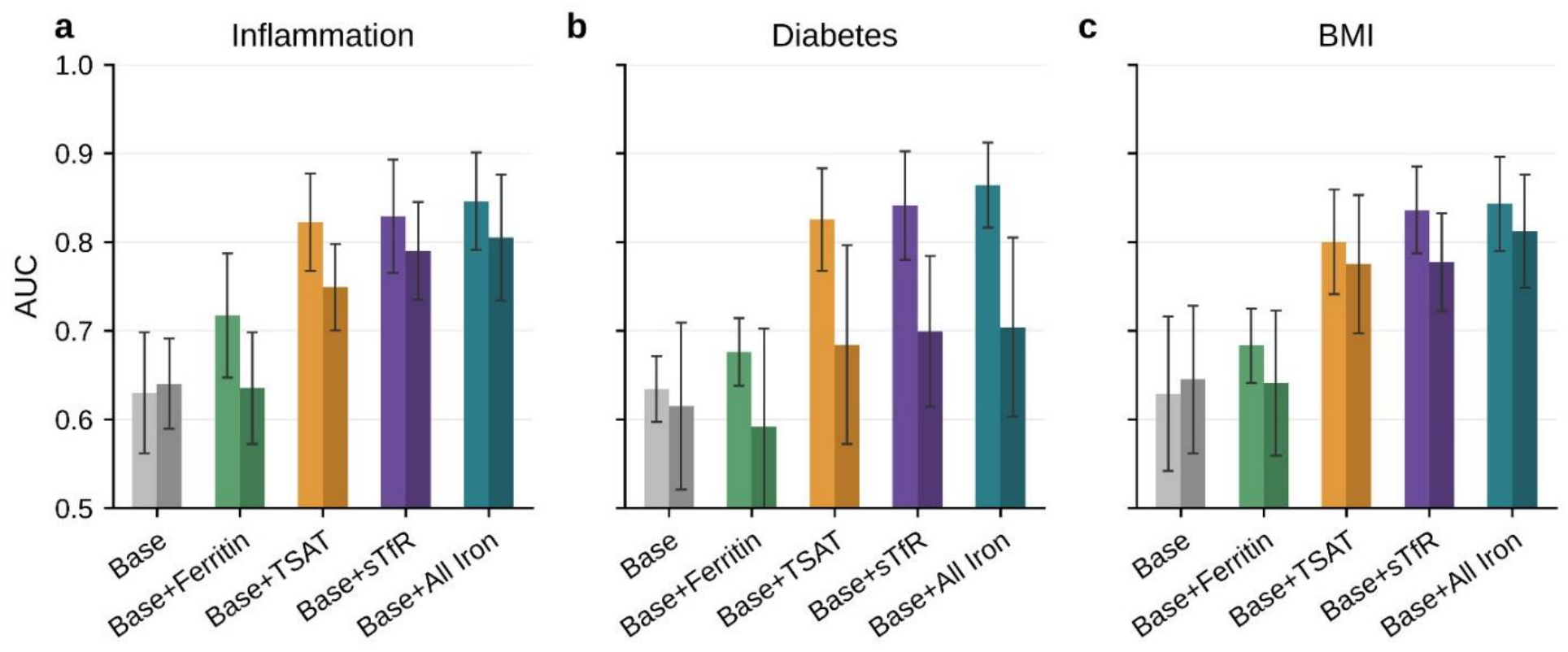
Incremental contribution of iron biomarkers to anemia classification across clinical strata. AUC (mean ± s.d., 10-fold cross-validation) of random forest models trained on demographic variables alone (Base) or supplemented with ferritin, TSAT, sTfR or all three. Results are stratified by **a.** CRP (≤3 versus >3 mg/L), **b.** diabetes status (absent versus present) and **c.** BMI (<30 versus ≥30 kg/m²). Lighter bars denote the reference stratum and darker bars the higher-risk stratum. The *y* axis begins at 0.5 (chance-level discrimination).

Among participants with elevated CRP (>3 mg/L), the addition of ferritin to the demographic baseline did not improve discrimination and was associated with a marginal reduction in AUC (ΔAUC −0.005). Reductions in the same direction were observed among participants with diabetes (ΔAUC −0.023) and obesity (ΔAUC −0.004). By contrast, the addition of TSAT or sTfR improved discrimination in every stratum examined. sTfR conferred the largest individual improvement in every stratum, although its advantage over TSAT was marginal among participants with diabetes or obesity. Under elevated CRP, both TSAT and sTfR conferred materially greater improvements than ferritin. The incremental contribution of all three biomarkers was attenuated among participants with diabetes.

These observations are concordant with the patterns of discordance described in Section 3.1. The strata in which ferritin conferred no improvement in discrimination (elevated CRP, diabetes and obesity) correspond to those in which discordance between ferritin and the other iron biomarkers was most pronounced. Because the reductions in AUC associated with ferritin were small, they should be interpreted as an absence of incremental benefit rather than evidence of a detrimental effect.

## 4. Discussion

This study provides a comprehensive epidemiological characterization of iron biomarker discordance in NHANES, highlighting three main observations. First, discordance was common and not randomly distributed. It was approximately twice as frequent in women as in men and was greater among participants with elevated CRP, obesity or diabetes. Second, in anemia classification models, sTfR conferred the largest and most consistent improvement in discrimination, followed by TSAT. The contribution of ferritin was smaller, depending on model class, and was absent in the strata in which discordance was greatest. Third, those strata correspond to the clinical settings in which ferritin’s validity as a marker of iron stores is known to be compromised.^5,27^ Taken together, these observations indicate that the interpretation of iron biomarkers is conditional on the clinical context in which it is measured.

The ranking of biomarkers in our models, with sTfR first, TSAT second and ferritin third, aligns with clinical studies using reference standards. In heart failure, TSAT and serum iron detected bone-marrow-confirmed iron deficiency, whereas ferritin did not; in inflammatory bowel disease, sTfR outperformed both ferritin and TSAT, consistent with meta-analytic evidence supporting sTfR and the sTfR/log ferritin index.^28^

Ferritin’s contribution, however, was model-dependent: it added little to logistic regression or support vector machines but substantially improved tree-based models. This may reflect a nonlinear relationship with anemia, as both low ferritin, indicating depleted iron stores, and elevated ferritin, associated with inflammation, can accompany anemia. Tree-based models can capture this nonlinearity, whereas linear models cannot, potentially explaining the tightly clustered ferritin SHAP values and its limited apparent contribution in logistic regression.

The pattern observed under inflammation is consistent with the established physiology of hepcidin. Hepcidin is a type II acute-phase protein whose hepatic synthesis is induced by interleukin-6 through STAT3 signaling. By binding ferroportin and inducing its internalization, hepcidin restricts iron export from macrophages and enterocytes.^29–32^ The result is hypoferremia and a fall in TSAT despite adequate or increased body iron. Ferritin, itself an acute-phase reactant, rises concurrently.^33^ Inflammation therefore displaces ferritin and TSAT in opposite directions, which would be expected to produce the widening of ferritin–TSAT discordance observed among participants with CRP > 3 mg/L. sTfR, by contrast, is shed from erythroid precursors in proportion to their transferrin receptor expression and reflects both erythroid mass and cellular iron deficit. It is substantially less affected by the acute-phase response than ferritin, although it is not wholly independent of inflammation. The SHAP analysis is consistent with this framework. sTfR was the dominant contributor to model output, and its attributions substantially exceeded those of every other feature.^34^ Ferritin, by contrast, contributed minimally: its attributions were negligible for most participants, and appreciable influence was confined to a small number of observations. Neither hepcidin nor the etiology of anemia was assessed, so this mechanistic interpretation remains a hypothesis that the present data are consistent with but cannot demonstrate.

Discordance was markedly higher in women than in men, even in the absence of systemic inflammation. This pattern persisted in sensitivity analyses using alternative cut-offs for ferritin, TSAT and sTfR (Table S1), indicating that it is unlikely to be an artifact of the thresholds chosen. The reasons for this sex difference cannot be determined from the present data, but two explanations seem plausible. First, premenopausal women tend to have lower iron stores, which places more of them close to the diagnostic cut-offs. Individuals near these thresholds are more likely to be classified differently by different markers, and the decline in discordance with age is consistent with this idea.^35^ Second, hepcidin and iron parameters vary across the menstrual cycle, which may affect circulating markers such as TSAT differently from storage markers such as ferritin.^36^ Because NHANES did not record menstrual phase, neither explanation could be tested here, and both warrant investigation in future studies.

These findings require careful delimitation. The models were trained to classify hemoglobin-defined anemia, not iron deficiency confirmed against a reference standard. The ordering of biomarkers therefore describes their contribution to anemia classification, not their diagnostic accuracy for iron deficiency. Because sTfR rises with erythropoietic drive of any cause, part of its contribution may reflect the erythroid response to anemia rather than iron status. The cross-sectional design precludes causal inference, and NHANES excludes institutionalized individuals, in whom discordance is likely to be most consequential. Inflammation was characterized by CRP alone, without hepcidin or α1-acid glycoprotein. Each biomarker was measured once, TSAT varies diurnally and sTfR is assay-specific.

Despite these limitations, the findings are important for computational tools that assess iron status, many of which use ferritin to define the outcome. Ferritin-based labels are least reliable in the groups where these tools may be most useful, and the resulting errors are likely to be systematic. Subsequent research should focus on context-aware weighting of biomarkers and evaluate their performance across sex and racial and ethnic groups.

Chronic kidney disease (CKD) is a key setting for such work. Inflammation, reduced erythropoietin production and functional iron deficiency coexist in CKD, and ferritin often stays elevated even when iron is unavailable for erythropoiesis.^37^ Studies examining the interplay between anemia and CKD suggest that context-aware interpretation of iron biomarkers may carry prognostic as well as diagnostic value in this population.

## 5. Conclusion

In this cross-sectional analysis of 5,066 non-pregnant adults from NHANES 2013–2018, ferritin, TSAT and sTfR frequently disagreed, and discordance was greater among women and among participants with elevated CRP, higher BMI or diabetes. In anemia classification models, sTfR and TSAT contributed more discriminative information than ferritin, most clearly in the inflammatory and metabolic strata in which ferritin’s contribution was smallest, consistent with its behavior as an acute-phase reactant.

Ferritin interpreted in isolation may therefore give an incomplete assessment of iron status in these groups, supporting multi-marker assessment interpreted considering each patient’s inflammatory and metabolic status. Because the design was cross-sectional and neither hepcidin nor menstrual phase was measured, longitudinal and sex-stratified studies, including institutionalized and dialysis populations, are needed to test these findings. These results establish physiological context as the first layer of the Context-Aware Hematological Intelligence framework, which Parts II and III extend to disease and data context.

## Supporting information

Supplementary Word File containing the supporting information, including protocols, algorithms, methods, figures, and tables.

## Supporting Information

Supporting Information: cohort selection flow diagram (Figure S1); biomarker cut-offs, discordance definitions and covariates; sensitivity analyses with alternative ferritin, TSAT and sTfR thresholds (Table S1) (PDF)

## Data Availability

Data Availability
This study used publicly available, deidentified data from the National Health and Nutrition Examination Survey.

https://www.cdc.gov/nchs/nhanes/

https://github.com/OmniHemEI/Iron-Biomarkers

## Acknowledgment

AA acknowledges fellowship support from the Spandan Education and Research Foundation Charitable Trust, West Bengal, India. PC gratefully acknowledges Prof. U. Deva Priyakumar and IHub-Data, IIIT Hyderabad, for their support and encouragement. The authors sincerely recognize Ms. Rosy Banerjee for her contributions in the preparation of this work and thank Mrs. Pritha Chatterjee for her valuable assistance. AI-assisted tools were used for drafting and language editing; all research direction, analyses and interpretation are the authors’ own. The authors reviewed and edited all content and take full responsibility for the work.

## Author Contributions

PC, NB and AA conceived the project. PC supervised the project. AA undertook literature review, model constructions and analyses. AA and PC wrote the manuscript. All authors read and approved the final version.

## Data Availability

This study used publicly available, de-identified data from the National Health and Nutrition Examination Survey (NHANES) 2013–2018. The analysis code is openly available at https://github.com/OmniHemEI/Iron-Biomarkers.

