## Supplementary Word File containing the supporting information, including protocols, algorithms, methods, figures, and tables. for "Context-Aware Hematological Intelligence: I. Utility and Discordance of Iron Biomarkers in Anemia"

------------------

^*^Corresponding author

Email:

Aakash Adhya: [aakash@omnihemei.com](mailto:aakash@omnihemei.com)

Nilotpal Banerjee: <nilotpalaiimsk@gmail.com>

Prathit Chatterjee: [prathit.chatterjee@ihub-data.iiit.ac.in](mailto:prathit.chatterjee@ihub-data.iiit.ac.in), [prathit@omnihemei.com](mailto:prathit@omnihemei.com)

**S1. Definitions, Cut-offs and Covariates**

Anemia: hemoglobin <13 g/dL in men and <12 g/dL in non-pregnant women (WHO criteria).

Primary iron deficiency cut-offs: serum ferritin <30 ng/mL; transferrin saturation (TSAT) <20%; soluble transferrin receptor (sTfR) >4.4 mg/L. TSAT was calculated as serum iron divided by total iron-binding capacity, multiplied by 100.

Pairwise discordance: the proportion of participants with complete data for both biomarkers in whom one biomarker indicated iron deficiency and the other did not (main text, eq 3).

Sensitivity cut-offs: ferritin <15 and <50 ng/mL; TSAT <16%; sTfR >3.5 mg/L, each varied one at a time with the other two held at the primary values (Table S1).

Inflammation: C-reactive protein (CRP) >3 mg/L. Body mass index (BMI) categories: ≤25, >25–30 and >30 kg/m². Diabetes: HbA1c ≥ 6.5% or fasting plasma glucose ≥ 126 mg/dL.

Covariates: age (18–40, 40–60 and ≥60 years), sex and race/ethnicity (Mexican American, other Hispanic, non-Hispanic White, non-Hispanic Black and non-Hispanic Asian).

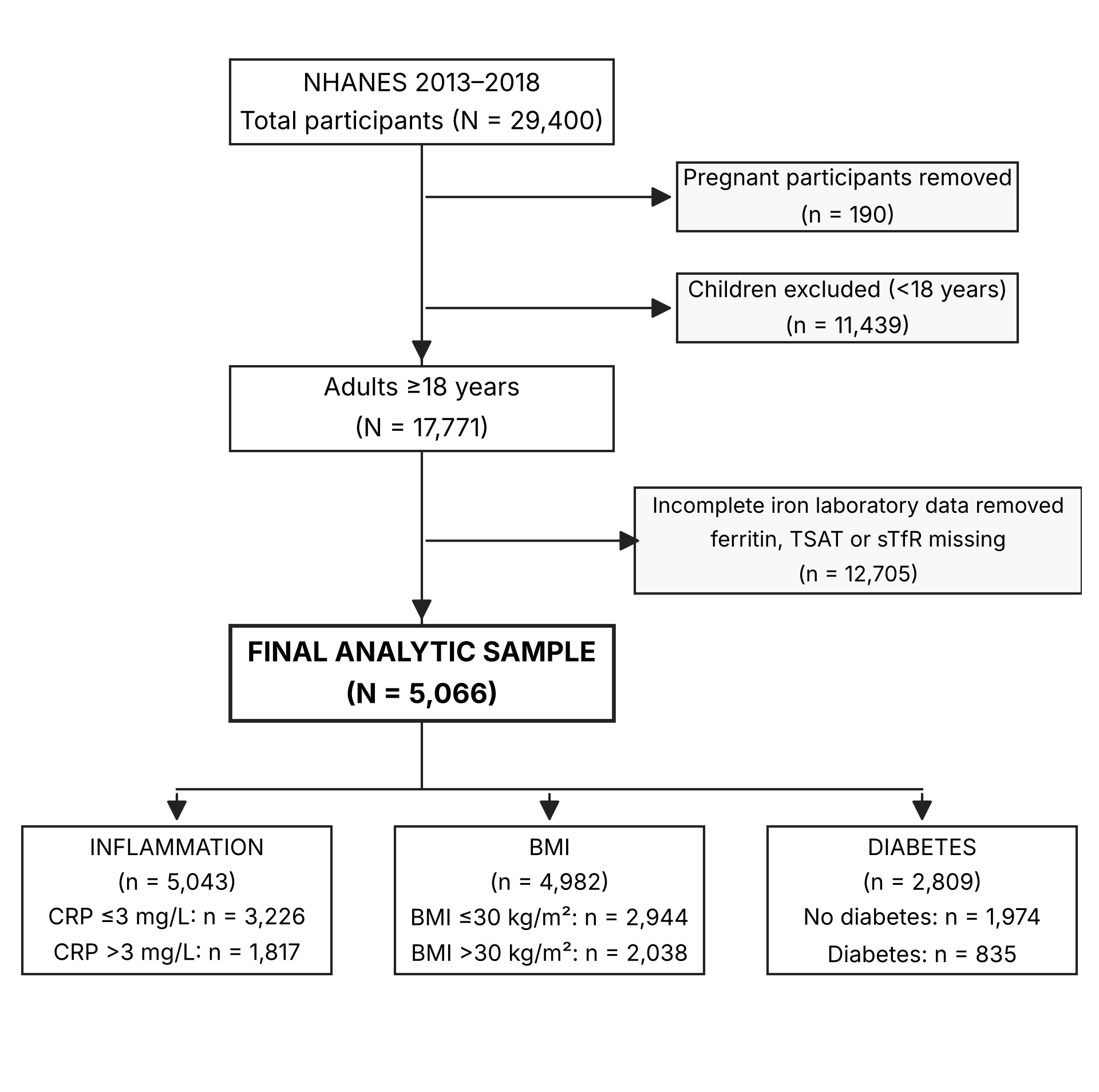

**Figure S1. Cohort selection.** Flow of participants from NHANES 2013–2018 to the final analytic sample (N = 5,066), with the subgroups available for inflammation, BMI and diabetes stratification.

**Table S1.** Sensitivity Analyses of Anemia Prevalence and Iron Marker Discordance under Alternative Biomarker Cut-offs. Each block varies one cut-off with the other two held at the primary values (ferritin <30 ng/mL, TSAT <20%, sTfR >4.4 mg/L); N and anemia prevalence do not depend on the cut-offs and are identical to Table 1. Values are survey-weighted percentages (95% CI). NH, non-Hispanic; CRP, C-reactive protein (mg/L); BMI, body mass index (kg/m²); TSAT, transferrin saturation; sTfR, soluble transferrin receptor.

| **Category** | **Subgroup** | **N** | **Anemia Prevalence (95% CI)** | **Ferritin vs. TSAT (%) discordance** | **Ferritin vs. sTfR (%) discordance** | **TSAT vs. sTfR (%) discordance** |
| --- | --- | --- | --- | --- | --- | --- |
| **Ferritin <15 ng/mL (TSAT <20%; sTfR >4.4 mg/L)** | | | | | | |
| Age | 18–40 years | 1,643 | 5.5 (4.3–6.7) | 22.3 (19.7–24.8) | 7.5 (6.0–9.0) | 22.4 (20.6–24.1) |
| Age | 40–60 years | 1,540 | 5.6 (3.9–7.3) | 18.3 (16.0–20.7) | 8.2 (6.2–10.1) | 19.0 (17.0–21.0) |
| Age | ≥60 years | 1,883 | 9.7 (7.3–12.1) | 18.6 (15.9–21.3) | 11.3 (8.9–13.8) | 16.0 (13.4–18.5) |
| Sex | Men | 2,456 | 4.3 (3.2–5.5) | 12.5 (10.5–14.4) | 7.6 (5.6–9.6) | 14.0 (12.5–15.6) |
| Sex | Women | 2,610 | 9.0 (7.3–10.8) | 26.8 (24.9–28.8) | 10.0 (8.4–11.6) | 24.4 (22.7–26.2) |
| Race/ethnicity | Mexican American | 709 | 5.5 (3.6–7.4) | 19.1 (16.0–22.2) | 6.1 (4.8–7.4) | 19.6 (16.2–23.1) |
| Race/ethnicity | Other Hispanic | 482 | 8.1 (4.6–11.5) | 21.8 (18.0–25.7) | 8.7 (5.4–12.0) | 22.0 (18.4–25.6) |
| Race/ethnicity | NH White | 1,776 | 4.9 (3.4–6.4) | 18.7 (16.7–20.6) | 7.8 (6.1–9.5) | 17.4 (16.0–18.8) |
| Race/ethnicity | NH Black | 1,129 | 18.5 (16.6–20.4) | 23.6 (20.8–26.4) | 16.8 (13.8–19.8) | 25.4 (21.7–29.2) |
| Race/ethnicity | NH Asian | 699 | 7.5 (5.0–9.9) | 18.8 (16.0–21.7) | 8.5 (5.2–11.8) | 22.0 (18.4–25.7) |
| Inflammation | Men (CRP ≤ 3) | 1,695 | 3.4 (2.3–4.4) | 7.8 (6.3–9.4) | 5.2 (3.2–7.1) | 10.0 (8.0–12.0) |
| Inflammation | Men (CRP > 3) | 750 | 6.5 (4.5–8.4) | 23.5 (18.2–28.9) | 13.3 (9.6–17.0) | 23.7 (19.4–28.0) |
| Inflammation | Women (CRP ≤ 3) | 1,531 | 8.3 (6.5–10.1) | 19.7 (17.3–22.1) | 9.4 (7.6–11.3) | 18.1 (16.3–19.9) |
| Inflammation | Women (CRP > 3) | 1,067 | 10.0 (7.7–12.4) | 37.9 (35.0–40.7) | 10.8 (8.2–13.3) | 34.0 (31.2–36.8) |
| BMI | Men (<25) | 622 | 6.0 (3.8–8.3) | 10.3 (5.9–14.6) | 4.0 (1.4–6.5) | 10.2 (7.4–13.1) |
| BMI | Men (25–30) | 860 | 4.6 (2.7–6.6) | 9.7 (6.7–12.7) | 7.5 (3.8–11.3) | 11.6 (8.8–14.3) |
| BMI | Men (≥30) | 931 | 2.5 (1.6–3.4) | 15.4 (12.2–18.5) | 9.6 (6.5–12.6) | 17.5 (14.3–20.7) |
| BMI | Women (<25) | 742 | 7.2 (4.9–9.5) | 20.7 (14.7–26.7) | 9.6 (7.2–12.0) | 18.8 (14.9–22.7) |
| BMI | Women (25–30) | 720 | 6.5 (5.0–8.0) | 21.7 (17.8–25.5) | 7.2 (5.4–9.0) | 21.3 (17.5–25.1) |
| BMI | Women (≥30) | 1,107 | 11.6 (8.7–14.5) | 34.9 (30.0–39.7) | 12.1 (9.2–15.0) | 30.7 (26.5–35.0) |
| Diabetes | Men, no diabetes | 936 | 2.5 (1.1–3.9) | 8.9 (6.5–11.4) | 5.7 (3.2–8.1) | 11.9 (9.5–14.4) |
| Diabetes | Men, diabetes | 437 | 12.2 (7.1–17.3) | 16.2 (11.7–20.7) | 20.3 (15.5–25.1) | 20.5 (15.3–25.7) |
| Diabetes | Women, no diabetes | 1,038 | 9.5 (7.0–11.9) | 23.8 (20.4–27.2) | 8.8 (7.1–10.6) | 22.5 (19.5–25.5) |
| Diabetes | Women, diabetes | 398 | 12.8 (7.5–18.0) | 38.4 (31.9–44.9) | 18.1 (12.8–23.5) | 27.1 (22.0–32.1) |
| **Ferritin <50 ng/mL (TSAT <20%; sTfR >4.4 mg/L)** | | | | | | |
| Age | 18–40 years | 1,643 | 5.5 (4.3–6.7) | 27.4 (24.2–30.7) | 29.0 (25.6–32.4) | 22.4 (20.6–24.1) |
| Age | 40–60 years | 1,540 | 5.6 (3.9–7.3) | 23.3 (19.8–26.8) | 19.5 (16.8–22.1) | 19.0 (17.0–21.0) |
| Age | ≥60 years | 1,883 | 9.7 (7.3–12.1) | 19.5 (16.1–22.9) | 17.3 (14.9–19.8) | 16.0 (13.4–18.5) |
| Sex | Men | 2,456 | 4.3 (3.2–5.5) | 14.9 (13.0–16.7) | 11.3 (9.0–13.6) | 14.0 (12.5–15.6) |
| Sex | Women | 2,610 | 9.0 (7.3–10.8) | 32.1 (29.1–35.1) | 32.8 (30.0–35.6) | 24.4 (22.7–26.2) |
| Race/ethnicity | Mexican American | 709 | 5.5 (3.6–7.4) | 22.8 (18.7–26.9) | 23.8 (20.4–27.3) | 19.6 (16.2–23.1) |
| Race/ethnicity | Other Hispanic | 482 | 8.1 (4.6–11.5) | 27.2 (22.5–31.9) | 30.4 (26.8–33.9) | 22.0 (18.4–25.6) |
| Race/ethnicity | NH White | 1,776 | 4.9 (3.4–6.4) | 23.9 (21.3–26.5) | 20.9 (17.8–24.0) | 17.4 (16.0–18.8) |
| Race/ethnicity | NH Black | 1,129 | 18.5 (16.6–20.4) | 23.2 (19.7–26.7) | 25.3 (21.6–29.1) | 25.4 (21.7–29.2) |
| Race/ethnicity | NH Asian | 699 | 7.5 (5.0–9.9) | 22.5 (19.4–25.5) | 22.4 (18.4–26.4) | 22.0 (18.4–25.7) |
| Inflammation | Men (CRP ≤ 3) | 1,695 | 3.4 (2.3–4.4) | 11.5 (9.6–13.5) | 10.8 (8.7–12.8) | 10.0 (8.0–12.0) |
| Inflammation | Men (CRP > 3) | 750 | 6.5 (4.5–8.4) | 22.8 (17.2–28.3) | 12.5 (8.1–16.9) | 23.7 (19.4–28.0) |
| Inflammation | Women (CRP ≤ 3) | 1,531 | 8.3 (6.5–10.1) | 31.1 (27.8–34.4) | 34.9 (31.9–38.0) | 18.1 (16.3–19.9) |
| Inflammation | Women (CRP > 3) | 1,067 | 10.0 (7.7–12.4) | 33.8 (29.3–38.4) | 29.6 (25.3–33.8) | 34.0 (31.2–36.8) |
| BMI | Men (<25) | 622 | 6.0 (3.8–8.3) | 13.1 (9.8–16.3) | 10.6 (7.3–13.8) | 10.2 (7.4–13.1) |
| BMI | Men (25–30) | 860 | 4.6 (2.7–6.6) | 12.0 (9.5–14.5) | 11.4 (7.1–15.7) | 11.6 (8.8–14.3) |
| BMI | Men (≥30) | 931 | 2.5 (1.6–3.4) | 17.4 (13.5–21.3) | 11.6 (8.7–14.5) | 17.5 (14.3–20.7) |
| BMI | Women (<25) | 742 | 7.2 (4.9–9.5) | 34.7 (28.4–41.0) | 39.1 (34.3–44.0) | 18.8 (14.9–22.7) |
| BMI | Women (25–30) | 720 | 6.5 (5.0–8.0) | 33.6 (29.4–37.7) | 34.7 (31.1–38.4) | 21.3 (17.5–25.1) |
| BMI | Women (≥30) | 1,107 | 11.6 (8.7–14.5) | 29.1 (25.4–32.9) | 26.9 (22.7–31.2) | 30.7 (26.5–35.0) |
| Diabetes | Men, no diabetes | 936 | 2.5 (1.1–3.9) | 13.5 (10.3–16.7) | 10.5 (7.4–13.5) | 11.9 (9.5–14.4) |
| Diabetes | Men, diabetes | 437 | 12.2 (7.1–17.3) | 14.1 (9.6–18.7) | 17.7 (12.7–22.8) | 20.5 (15.3–25.7) |
| Diabetes | Women, no diabetes | 1,038 | 9.5 (7.0–11.9) | 31.4 (26.9–35.8) | 37.4 (34.3–40.4) | 22.5 (19.5–25.5) |
| Diabetes | Women, diabetes | 398 | 12.8 (7.5–18.0) | 28.3 (21.0–35.6) | 25.5 (20.2–30.8) | 27.1 (22.0–32.1) |
| **TSAT <16% (ferritin <30 ng/mL; sTfR >4.4 mg/L)** | | | | | | |
| Age | 18–40 years | 1,643 | 5.5 (4.3–6.7) | 17.3 (15.0–19.6) | 17.4 (15.7–19.1) | 13.3 (10.8–15.9) |
| Age | 40–60 years | 1,540 | 5.6 (3.9–7.3) | 10.7 (9.0–12.5) | 11.2 (8.9–13.5) | 11.8 (9.9–13.7) |
| Age | ≥60 years | 1,883 | 9.7 (7.3–12.1) | 9.6 (7.7–11.5) | 11.1 (9.2–13.0) | 11.0 (8.7–13.2) |
| Sex | Men | 2,456 | 4.3 (3.2–5.5) | 5.2 (3.8–6.6) | 7.5 (5.5–9.6) | 8.7 (6.8–10.7) |
| Sex | Women | 2,610 | 9.0 (7.3–10.8) | 20.0 (17.6–22.4) | 19.1 (17.4–20.8) | 15.3 (13.4–17.3) |
| Race/ethnicity | Mexican American | 709 | 5.5 (3.6–7.4) | 12.8 (11.0–14.7) | 13.5 (10.2–16.8) | 9.8 (7.2–12.4) |
| Race/ethnicity | Other Hispanic | 482 | 8.1 (4.6–11.5) | 18.9 (14.5–23.3) | 19.4 (14.6–24.2) | 12.3 (8.3–16.2) |
| Race/ethnicity | NH White | 1,776 | 4.9 (3.4–6.4) | 12.0 (10.5–13.5) | 11.9 (10.1–13.8) | 10.8 (8.8–12.8) |
| Race/ethnicity | NH Black | 1,129 | 18.5 (16.6–20.4) | 12.1 (9.3–14.8) | 20.2 (16.4–23.9) | 17.8 (14.9–20.7) |
| Race/ethnicity | NH Asian | 699 | 7.5 (5.0–9.9) | 13.8 (11.1–16.4) | 14.0 (11.2–16.8) | 14.8 (12.0–17.7) |
| Inflammation | Men (CRP ≤ 3) | 1,695 | 3.4 (2.3–4.4) | 3.7 (2.5–4.8) | 5.7 (3.7–7.6) | 6.0 (4.1–7.9) |
| Inflammation | Men (CRP > 3) | 750 | 6.5 (4.5–8.4) | 8.9 (5.7–12.1) | 11.9 (7.8–15.9) | 15.1 (11.9–18.3) |
| Inflammation | Women (CRP ≤ 3) | 1,531 | 8.3 (6.5–10.1) | 19.3 (16.8–21.7) | 20.1 (18.1–22.1) | 11.1 (9.1–13.2) |
| Inflammation | Women (CRP > 3) | 1,067 | 10.0 (7.7–12.4) | 21.3 (18.2–24.5) | 17.5 (14.3–20.6) | 21.7 (17.8–25.6) |
| BMI | Men (<25) | 622 | 6.0 (3.8–8.3) | 3.8 (1.7–5.9) | 3.7 (1.3–6.1) | 4.7 (3.1–6.2) |
| BMI | Men (25–30) | 860 | 4.6 (2.7–6.6) | 3.9 (2.8–5.1) | 7.5 (4.3–10.7) | 6.7 (3.7–9.8) |
| BMI | Men (≥30) | 931 | 2.5 (1.6–3.4) | 6.5 (3.5–9.5) | 9.7 (6.6–12.8) | 12.1 (8.4–15.9) |
| BMI | Women (<25) | 742 | 7.2 (4.9–9.5) | 23.7 (20.7–26.6) | 24.1 (21.1–27.2) | 11.7 (8.0–15.3) |
| BMI | Women (25–30) | 720 | 6.5 (5.0–8.0) | 16.0 (12.0–20.0) | 16.1 (13.6–18.7) | 12.6 (10.6–14.6) |
| BMI | Women (≥30) | 1,107 | 11.6 (8.7–14.5) | 20.3 (16.5–24.1) | 17.3 (14.4–20.2) | 19.9 (15.7–24.0) |
| Diabetes | Men, no diabetes | 936 | 2.5 (1.1–3.9) | 4.1 (2.7–5.6) | 6.8 (3.8–9.9) | 7.1 (5.0–9.3) |
| Diabetes | Men, diabetes | 437 | 12.2 (7.1–17.3) | 7.4 (2.5–12.3) | 15.3 (11.0–19.7) | 18.4 (11.7–25.2) |
| Diabetes | Women, no diabetes | 1,038 | 9.5 (7.0–11.9) | 21.4 (18.4–24.4) | 21.5 (18.6–24.5) | 14.7 (11.9–17.5) |
| Diabetes | Women, diabetes | 398 | 12.8 (7.5–18.0) | 18.2 (13.0–23.5) | 20.4 (13.7–27.0) | 19.0 (13.9–24.1) |
| **sTfR >3.5 mg/L (ferritin <30 ng/mL; TSAT <20%)** | | | | | | |
| Age | 18–40 years | 1,643 | 5.5 (4.3–6.7) | 22.8 (20.3–25.2) | 22.8 (20.2–25.3) | 21.6 (18.9–24.4) |
| Age | 40–60 years | 1,540 | 5.6 (3.9–7.3) | 18.3 (16.2–20.3) | 19.9 (16.6–23.2) | 21.2 (18.5–23.9) |
| Age | ≥60 years | 1,883 | 9.7 (7.3–12.1) | 17.0 (14.8–19.1) | 28.9 (25.1–32.7) | 26.5 (22.2–30.7) |
| Sex | Men | 2,456 | 4.3 (3.2–5.5) | 12.4 (10.7–14.1) | 21.3 (18.0–24.6) | 21.9 (18.8–25.0) |
| Sex | Women | 2,610 | 9.0 (7.3–10.8) | 26.3 (23.7–28.8) | 25.7 (23.0–28.4) | 23.8 (21.2–26.4) |
| Race/ethnicity | Mexican American | 709 | 5.5 (3.6–7.4) | 19.7 (16.2–23.3) | 18.4 (15.8–20.9) | 19.5 (16.6–22.3) |
| Race/ethnicity | Other Hispanic | 482 | 8.1 (4.6–11.5) | 22.2 (18.6–25.8) | 24.6 (21.6–27.5) | 24.2 (20.6–27.8) |
| Race/ethnicity | NH White | 1,776 | 4.9 (3.4–6.4) | 18.6 (17.0–20.2) | 21.9 (18.6–25.2) | 20.8 (17.9–23.7) |
| Race/ethnicity | NH Black | 1,129 | 18.5 (16.6–20.4) | 22.1 (19.8–24.4) | 37.8 (33.0–42.6) | 34.7 (30.0–39.4) |
| Race/ethnicity | NH Asian | 699 | 7.5 (5.0–9.9) | 18.7 (15.7–21.6) | 24.0 (20.8–27.1) | 26.3 (22.2–30.5) |
| Inflammation | Men (CRP ≤ 3) | 1,695 | 3.4 (2.3–4.4) | 8.3 (6.7–9.9) | 17.7 (13.6–21.7) | 19.1 (15.3–22.9) |
| Inflammation | Men (CRP > 3) | 750 | 6.5 (4.5–8.4) | 22.3 (17.4–27.1) | 29.6 (25.4–33.8) | 28.4 (23.7–33.1) |
| Inflammation | Women (CRP ≤ 3) | 1,531 | 8.3 (6.5–10.1) | 22.5 (19.7–25.3) | 23.5 (20.7–26.3) | 19.6 (16.9–22.4) |
| Inflammation | Women (CRP > 3) | 1,067 | 10.0 (7.7–12.4) | 32.2 (28.4–36.0) | 28.8 (24.9–32.7) | 30.0 (25.9–34.1) |
| BMI | Men (<25) | 622 | 6.0 (3.8–8.3) | 10.0 (7.2–12.8) | 15.7 (10.4–21.0) | 14.5 (10.0–19.1) |
| BMI | Men (25–30) | 860 | 4.6 (2.7–6.6) | 9.6 (7.7–11.6) | 17.9 (12.2–23.6) | 21.2 (14.8–27.6) |
| BMI | Men (≥30) | 931 | 2.5 (1.6–3.4) | 15.3 (12.1–18.6) | 27.4 (23.4–31.4) | 26.3 (23.8–28.7) |
| BMI | Women (<25) | 742 | 7.2 (4.9–9.5) | 24.8 (20.5–29.0) | 26.3 (22.6–30.0) | 20.6 (15.8–25.5) |
| BMI | Women (25–30) | 720 | 6.5 (5.0–8.0) | 23.7 (20.1–27.3) | 21.5 (18.3–24.8) | 22.4 (18.2–26.6) |
| BMI | Women (≥30) | 1,107 | 11.6 (8.7–14.5) | 29.2 (23.9–34.5) | 27.8 (23.8–31.9) | 26.9 (23.2–30.5) |
| Diabetes | Men, no diabetes | 936 | 2.5 (1.1–3.9) | 10.1 (7.5–12.8) | 18.2 (12.4–24.0) | 18.9 (14.8–23.0) |
| Diabetes | Men, diabetes | 437 | 12.2 (7.1–17.3) | 12.5 (8.8–16.3) | 36.1 (27.7–44.5) | 35.6 (27.0–44.2) |
| Diabetes | Women, no diabetes | 1,038 | 9.5 (7.0–11.9) | 24.9 (20.8–29.0) | 26.5 (23.8–29.1) | 22.7 (19.2–26.2) |
| Diabetes | Women, diabetes | 398 | 12.8 (7.5–18.0) | 30.0 (23.2–36.9) | 34.4 (26.9–41.9) | 24.7 (20.0–29.4) |
